# Tendon-load-guided neuromuscular electrical stimulation for calf muscle rehabilitation after surgical Achilles tendon rupture: protocol development and pilot feasibility

**DOI:** 10.64898/2026.12.05.26369619

**Authors:** Shabnam Rahimnezhad Baghche Jooghi, Heer Patel, Sarah Thompson Murray, Morgan Voulo, Dov Bader, Cristy N. French, Paul Herickhoff, Daniel Humberto Cortes Correales

## Abstract

Achilles tendon rupture (ATR) is often followed by calf muscle atrophy. Controlled muscle activity during early tendon healing may mitigate atrophy; however, existing neuromuscular electrical stimulation (NMES) protocols do not account for the evolving mechanical capacity of the healing tendon. This study developed and preliminarily evaluated a tendon-load-guided NMES protocol for early rehabilitation following surgical ATR repair.

The study comprised three phases involving separate participant cohorts. In Phase I, shear wave elastography (SWE) measurements from 10 patients with surgically repaired ATR were combined with published biomechanical relationships to estimate a time-dependent tendon load-tolerance boundary. In Phase II, stimulation-induced plantarflexion torque was measured in 17 healthy participants using a dynamometer to estimate tendon loads associated with different electrode placements and stimulation intensities. In Phase III, eight patients with surgically repaired ATR (seven receiving NMES and one receiving standard rehabilitation) were enrolled to assess feasibility, adherence, acceptability, data completeness, and adverse events.

In Phase I, the mean injured-to-contralateral tendon elastography ratio increased from approximately 0.30 at week 2 to 0.63 at week 12, consistent with published longitudinal data. Findings from Phases I and II informed the development of a protocol recommending the initiation of partial muscle contractions approximately one week after surgery, with progression to full contractions from week 4 onward. In Phase III, eight of nine eligible patients enrolled and completed the study. Seven participants were assigned to the NMES group and one to the control group. Adherence data were available for six of the seven NMES participants, all of whom demonstrated adherence rates exceeding 85%. No adverse events were reported during the six-week intervention. Exploratory observations suggested a possible association between NMES adherence and calf muscle volume preservation. However, only two participants performed a single-leg heel-rise test at 12 weeks, and efficacy could not be evaluated.

The protocol was feasible in this small cohort, with high adherence and no observed adverse events. These preliminary findings can inform the design of a larger randomized controlled trial.

**Clinical trial registration:** <u>ClinicalTrials.gov</u> NCT04727047 (registered 15 October 2020).

## Introduction

Achilles tendon rupture (ATR) predominantly affects physically active adults, with its incidence increasing worldwide[1, 2]. Operative and nonoperative management yield comparable rerupture rates and acceptable complication profiles[3, 4]. Also, rehabilitation strategies have evolved considerably since the 1980s, shifting from prolonged immobilization toward early mobilization and protected weight-bearing [5]. There is also a trend toward reducing plantarflexion positioning and introducing dorsiflexion loading earlier in rehabilitation [6]. Despite these changes, problems in calf muscle strength, endurance, and functional performance remain common [7, 8, 9]. These long-term functional impairments are strongly associated with structural and architectural changes in the muscle–tendon unit [10], including tendon elongation [11], increased tendon cross-sectional area [12], altered mechanical properties [9, 13], and substantial calf muscle atrophy [11, 13]. These changes develop rapidly during the initial weeks after injury and tend to plateau over subsequent months [8], highlighting the need for early rehabilitation strategies that preserve muscle function while protecting the healing tendon.

Neuromuscular electrical stimulation (NMES) may help reduce muscle atrophy by eliciting muscle contractions when voluntary muscle activation is impaired [11, 14]. Its efficacy has been extensively studied in other orthopedic populations, particularly after anterior cruciate ligament reconstruction and total knee arthroplasty, where NMES has been associated with improvements in muscle strength and functional recovery [14]. However, relatively few studies have examined its application following Achilles tendon rupture (ATR) [11, 15]. Existing ATR protocols vary considerably in stimulation frequency, pulse width, duty cycle, treatment duration, and contraction intensity (S1 Table). Importantly, none of these protocols prescribe stimulation intensity according to the changing mechanical capacity of the healing tendon. This represents an important limitation because electrically induced muscle contractions must balance the competing needs of the tendon during healing.

A major challenge during rehabilitation is balancing the competing mechanical and biological demands of muscle activation and tendon protection across the overlapping phases of healing. Rest is essential during the initial inflammatory and proliferative stages, whereas controlled mechanical loading should be introduced during the remodeling stage, which begins before inflammation has fully resolved [15]. Clinicians must therefore balance the need to protect the healing tendon with the need to restore muscle activity, despite having limited objective information about the tendon’s mechanical capacity. A major barrier to mechanically guided rehabilitation is the lack of a practical method for estimating the load tolerance of the healing Achilles tendon in vivo. Direct measurement of ultimate tendon strength requires destructive tensile testing and is therefore not feasible in patients. Consequently, the load-bearing capacity of the healing tendon cannot be measured directly during rehabilitation, and current NMES protocols remain largely empirical, with progression based primarily on postoperative timelines rather than tendon-specific mechanical characteristics.

Shear wave elastography (SWE) is a noninvasive imaging technique that can be used to assess tendon stiffness, which changes during the healing process [16]. Because SWE-derived measurements reflect changes in tendon mechanical properties, longitudinal assessments may be incorporated into biomechanical models to estimate changes in the load-bearing capacity of the healing tendon over time. This approach could provide a rationale for progressing NMES according to the estimated mechanical capacity of the tendon rather than relying solely on predetermined postoperative timelines.

Accordingly, this study was conducted in three sequential phases to develop and preliminarily evaluate a tendon-load-guided NMES rehabilitation protocol after surgical ATR repair. The detailed methodology for each phase is described in the Materials and Methods section. As a protocol-development and pilot-feasibility study, the primary objective was not to establish clinical efficacy but to develop the methodological framework and determine the feasibility needed to support a future adequately powered randomized controlled trial.

## Materials and methods

### Study design

This study was conducted in three sequential phases (Fig 1). Phase I integrated longitudinal SWE measurements with published biomechanical relationships to develop a model for estimating the evolving load tolerance of the healing Achilles tendon and to establish a tendon load-guided NMES protocol for the first six postoperative weeks. Phase II aimed to estimate the load induced by NMES on the calf muscles; 17 healthy participants were recruited, and plantarflexion torque was measured using a dynamometer to estimate the load applied by NMES to the muscle–tendon unit. Phase III evaluated the preliminary feasibility of implementing the proposed protocol in patients following surgical Achilles tendon rupture (ATR) repair. Feasibility outcomes included recruitment, adherence, acceptability, and safety. Exploratory clinical measures were also collected to characterize pain, physical activity, patient-reported outcomes, calf muscle volume, and functional performance.

**Fig 1.**
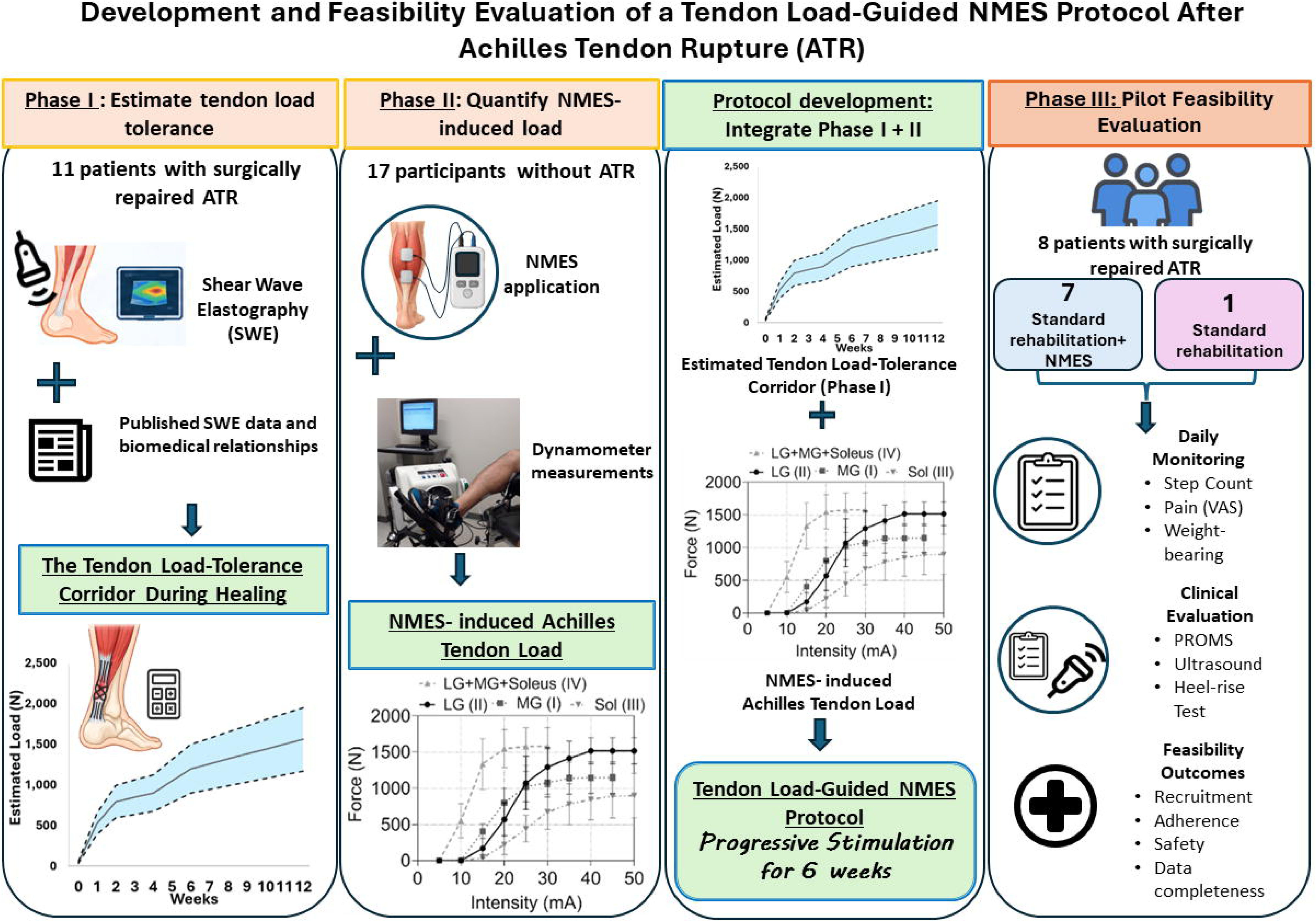
Overview of the three-phase study design. Phase I: Estimated the mechanical load tolerance of the healing Achilles tendon using shear wave elastography and biomechanical modeling. Phase II: Quantified NMES-induced Achilles tendon load using dynamometer measurements. Results from Phases I and II were integrated to develop a tendon load-guided NMES rehabilitation protocol. Phase III: Evaluated the feasibility of implementing the tendon load-guided NMES protocol after surgical Achilles tendon rupture repair.

Separate cohorts of participants were recruited for each phase. The study was registered with <u>ClinicalTrials.gov</u> (NCT04727047; registered 15 October 2020) and was approved by the Pennsylvania State University Institutional Review Board (STUDY00016462 for Phase I, STUDY00008616 for Phase II, and STUDY00016121, SITE00001255 for Phase III). Written informed consent was obtained from all participants before enrollment. This study is reported according to the CONSORT statement for randomized evaluations of behavioral and public health interventions (S2 Checklist).

### Phase I: Estimation of tendon load tolerance

#### Recruitment for Phase I

Ten participants who underwent surgical repair of an acute Achilles tendon rupture were recruited between June 8, 2021, and July 25, 2022, from Hershey Medical Center and Penn State Health Physical Therapy. Inclusion criteria were age 18–65 years and surgical treatment for ATR. Exclusion criteria were inability to understand spoken English; nonoperative or augmented repair; fluoroquinolone-associated rupture; allergy to ultrasound gel; impaired mobility; and comorbidities that could impair healing, including diabetes and vascular disease. All participants provided written informed consent before data collection. Following surgery, participants underwent postoperative rehabilitation according to the programs prescribed by their treating surgeons.

#### SWE procedure

SWE assessments were performed approximately 2, 4, 6, and 12 weeks after surgery, depending on participant availability. To minimize tendon loading during imaging, participants were positioned prone on the examination table with both legs fully supported and the ankle maintained in a relaxed position. Shear wave speed was measured in the repaired Achilles tendon and at the corresponding anatomical location in the contralateral healthy tendon. Representative B-mode images are shown in Fig 2.

**Fig 2.**
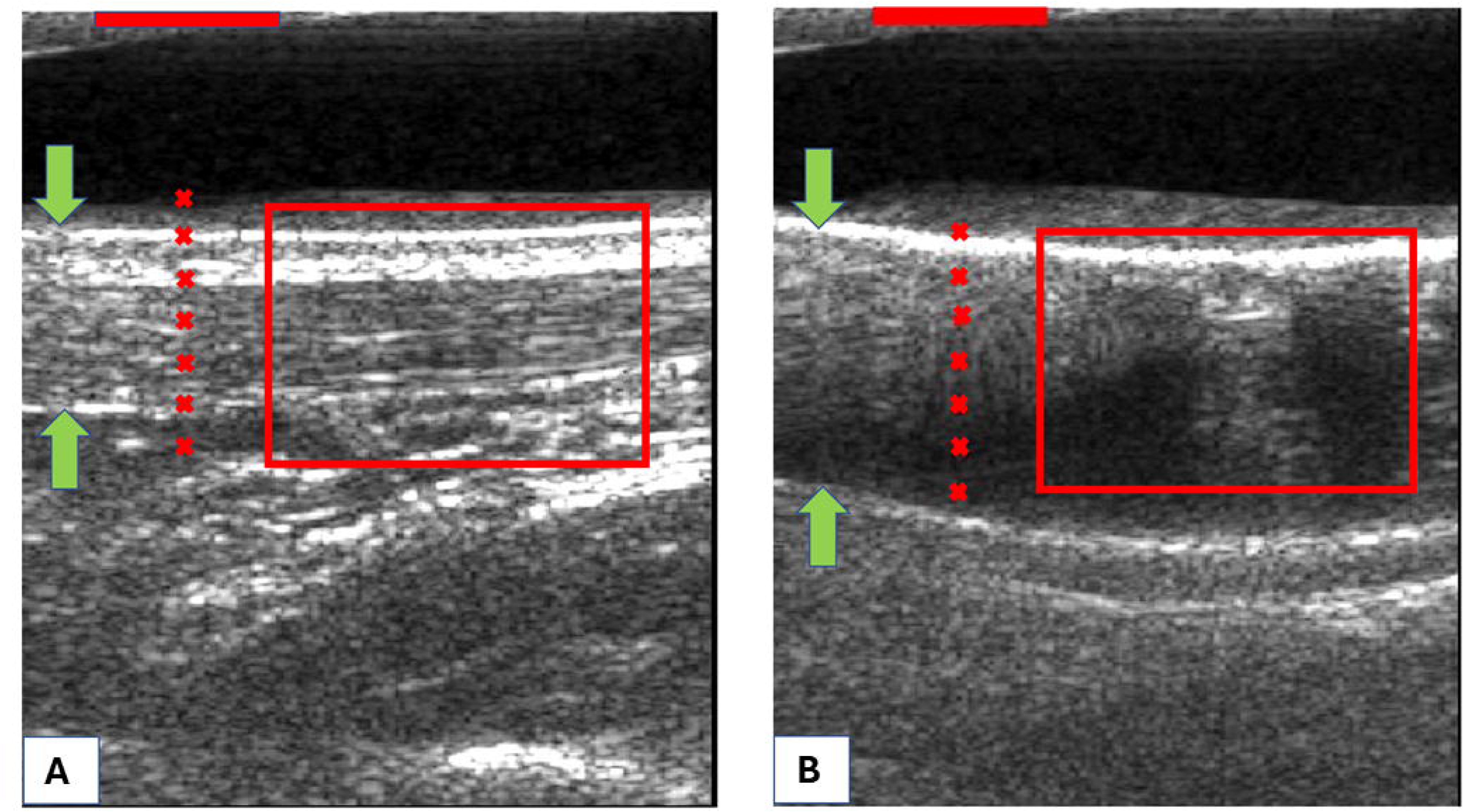
Representative B-mode images of the (a) contralateral healthy Achilles tendon and (b) repaired Achilles tendon at 12 weeks postoperatively. The red rectangle indicates the region of interest (ROI) used for shear wave elastography measurements.

A rectangular region of interest (ROI), approximately 5 mm in depth, was placed within the tendon to calculate the mean shear wave speed. Five consecutive measurements were acquired at each assessment, and their average was used for analysis. To reduce inter-individual variability and minimize measurement error, shear wave speed values were normalized to those of the contralateral healthy tendon.

### Phase II: Quantification of NMES-induced load

#### Recruitment for Phase II

Seventeen healthy participants (mean ±SD age 34 ± 16 years; height, 171.8 ± 10.7 cm; weight, 75.1 ± 18.4 kg; BMI, 26.2 kg/m²) were recruited for Phase II to characterize the mechanical load generated by neuromuscular electrical stimulation (NMES). Recruitment for this phase took place from April 4, 2019, to October 1, 2019.

#### NMES-induced load procedure

Participants were seated in a chair attached to a Biodex 4 dynamometer (Biodex Medical Systems, Shirley, NY, USA), and the foot was secured to the dynamometer footplate (Fig 3A). Humac 2015 software (CSMi, Stoughton, MA, USA) was used to record the dynamometer data. Before stimulation at each ankle position, the passive baseline torque was zeroed with the muscle at rest so that the recorded torque reflected the NMES-induced torque increment. NMES was applied using a dual-channel stimulator, with electrodes positioned over the plantar-flexor muscles according to four stimulation configurations (Fig 3B): (I) medial gastrocnemius, (II) lateral gastrocnemius, (III) soleus, and (IV) total calf. Stimulation was delivered at 50 Hz with a pulse width of 300 μs. For each stimulation configuration, NMES intensity was progressively increased in incremental steps, and the resulting plantarflexion torque was recorded using the dynamometer. Measurements were performed at four ankle positions corresponding to 0°, 10°, 20°, and 30° of plantarflexion (Fig 3C).

**Fig 3.**
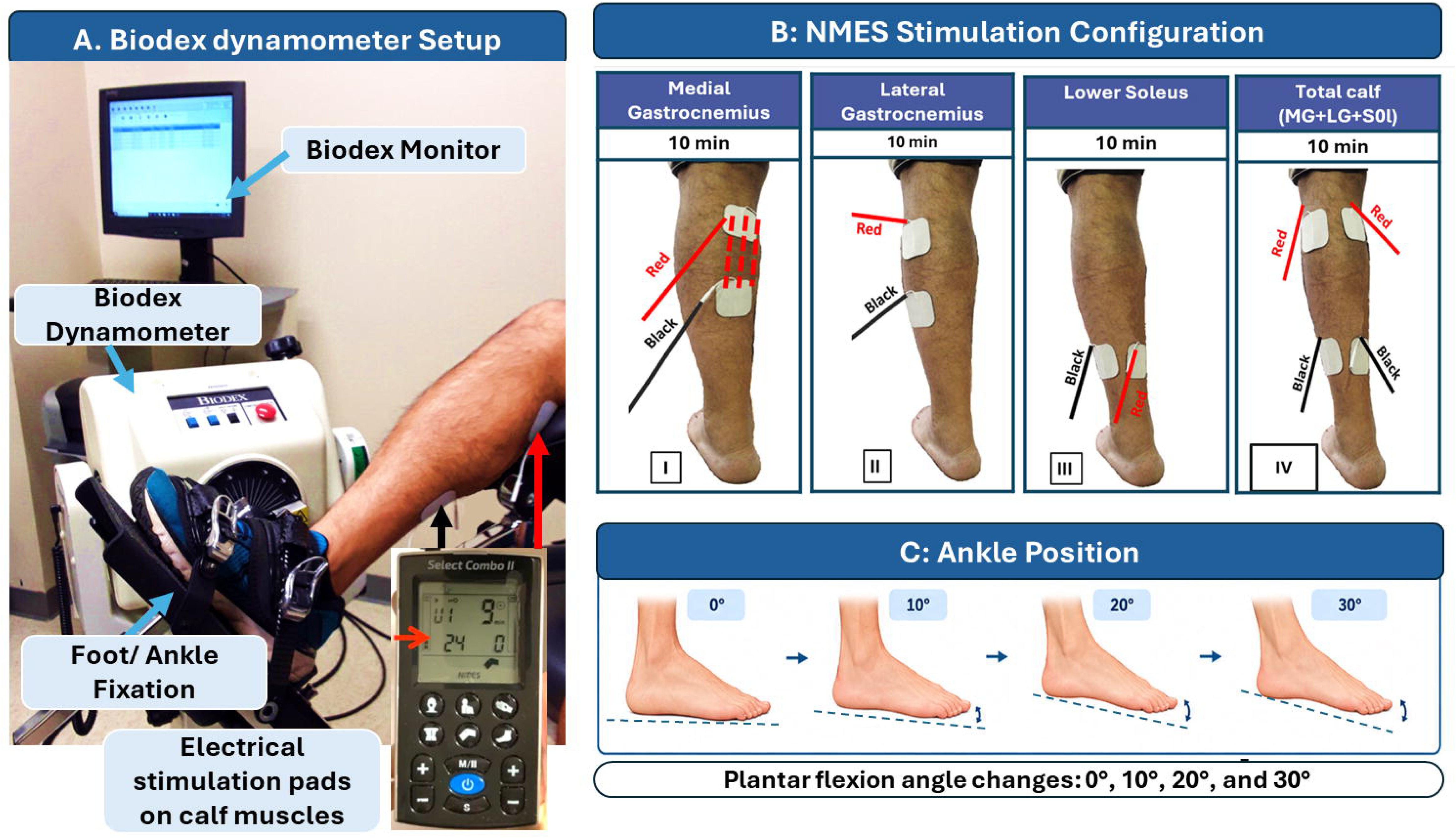
Experimental setup for quantifying NMES-induced mechanical loading. (A) Experimental setup showing participant positioning on the Biodex 4 dynamometer, foot and ankle fixation, and NMES application. (B) Four NMES stimulation configurations: (I) medial gastrocnemius, (II) lateral gastrocnemius, (III) soleus, and (IV) total calf muscles. Red and black lines indicate the positive and negative electrode leads, respectively. (C) Ankle plantarflexion positions used during testing: 0°, 10°, 20°, and 30°.

Assuming an Achilles tendon moment arm of 0.05 m, defined as the perpendicular distance from the center of rotation of the ankle joint to the line of action of the Achilles tendon force [17], the maximum Achilles tendon load induced by NMES for each stimulation configuration was estimated using Eq 1:

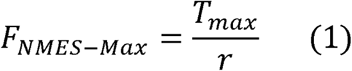

Where *F_NMEs_*-*_Max_* is the estimated Achilles tendon load,*T_Max_* is the maximum plantar-flexion torque measured by the dynamometer for each stimulation configuration, and r is the Achilles tendon moment arm, defined as the perpendicular distance between the Achilles tendon’s line of action and the ankle joint’s axis of rotation (0.05 m).

#### Tendon mechanical load tolerance estimation

To estimate the tolerable load of the tendon during healing, we used Eq 2. The procedure for deriving this equation is detailed in S3 Appendix. The allowable tendon force at each intermediate postoperative week was then estimated by linearly scaling the allowable force between the week-1 and week-12 functional endpoints according to the relative progression of tendon shear modulus:

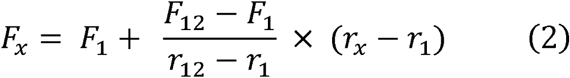

where *F_x_* is the estimated allowable tendon force at x postoperative weeks,*F_1_* is the conservative week-1 allowable force, F*_12_* is the week-12 functional reference force. *r_1_,r_12_* and *r_x_* represent the ratio of the tendon shear modulus at weeks 1, 12, and *x*, respectively.

#### NMES protocol formulation

The longitudinal SWE measurements and biomechanical relationships described in Phase I were used to estimate the load-tolerance capacity of the healing Achilles tendon over the postoperative period. The plantarflexion torque measured during NMES testing in Phase II was used to estimate the corresponding Achilles tendon load. These estimates were integrated to develop a progressive, tendon-load-guided NMES rehabilitation protocol. NMES intensity was selected and progressed such that the estimated NMES-induced Achilles tendon load remained within the estimated load-tolerance corridor of the healing tendon during the first six postoperative weeks.

### Phase III: Pilot feasibility evaluation

#### Recruitment for Phase III

Phase III was designed as a pilot feasibility study to evaluate the implementation of the tendon-load-guided NMES protocol following surgical repair of an ATR. The original recruitment target for Phase III was 50 participants, with 25 participants planned for each study group. However, recruitment was substantially lower than anticipated, primarily because of the limited number of patients undergoing surgical Achilles tendon repair at the Penn State recruitment site and lower-than-anticipated recruitment through the University of Delaware.

During the recruitment period (2/15/2023 to 9/14/2024), 10 patients who had undergone surgical repair of an Achilles tendon rupture (ATR) were identified. Of these, nine met the study eligibility criteria. One eligible patient declined participation because of the distance to the study location. Eight participants subsequently enrolled in Phase III.

Data from all eight participants, including seven recruited through Pennsylvania State University and one recruited through the University of Delaware, were included in the present analysis. Participant enrollment, allocation, and inclusion in the analysis are summarized in Fig. 4.

**Fig 4.**
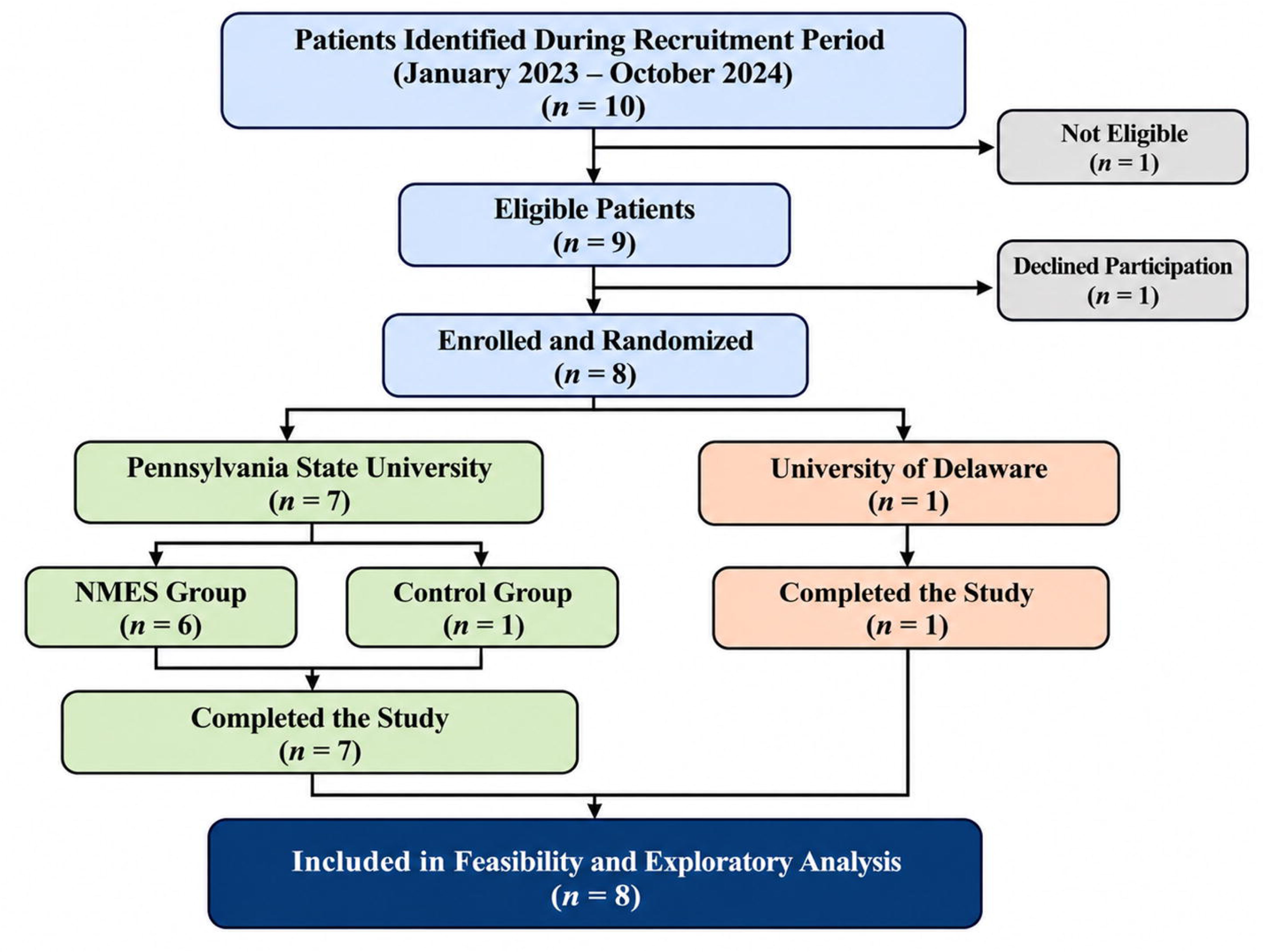
Flowchart of the Study

#### NMES intervention procedure

Following informed consent, all participants received an instructional booklet describing the rehabilitation protocol and study procedures, as well as a pedometer to monitor daily step counts. Participants allocated to the NMES group were additionally provided with an InTENSity Select Combo II battery-operated, dual-channel pulse generator for home use.

NMES training included written instructions, an in-person demonstration, and access to an instructional video via a QR code (S4). Stimulation parameters and electrode placement were adjusted weekly according to the rehabilitation protocol.

Study data were collected and managed using REDCap (Research Electronic Data Capture; Vanderbilt University, Nashville, TN, USA), a secure, web-based platform for research data management.

#### Feasibility outcomes

The prespecified feasibility outcomes were protocol adherence, acceptability, data completeness, and safety. Protocol adherence was assessed using device logs and participant self-reports collected via REDCap. In Penn State recruited subjects, device memory data and REDCap data were examined and compared with patient reports (during each visit) to confirm that the records were sufficiently accurate. Acceptability was evaluated based on participants’ ability to use the NMES device independently and their reported experiences with the intervention. Data completeness was assessed as the proportion of scheduled study assessments completed. Safety was evaluated by monitoring adverse events, including tendon re-rupture, severe pain requiring treatment discontinuation, and NMES-related skin irritation.

The prespecified feasibility criteria were: (1) recruitment of more than 50% of eligible patients; (2) protocol adherence greater than 80%; (3) no serious NMES-related adverse events; and (4) completeness of more than 90% of primary outcome data.

#### Exploratory outcomes

Exploratory outcomes were collected to characterize recovery during the six-week intervention and subsequent follow-up period and to inform the design of future randomized controlled trials.

##### Daily logs

Participants completed daily electronic surveys reporting step count, surgery-related pain using a visual analog scale (VAS; 0–10), and the estimated percentage of body weight borne by the affected limb (0–100%). Data were collected for up to 42 days and aggregated into weekly averages.

##### Patient-reported outcome measures

Patient-reported outcome measures (PROMs) were collected at 6 and 12 weeks postoperatively. These included the Achilles Tendon Total Rupture Score (ATRS), Foot and Ankle Outcome Score (FAOS), Physical Activity Scale (PAS), and Tampa Scale for Kinesiophobia.

##### Muscle volume estimation

Gastrocnemius and soleus muscle volumes were estimated at 6 and 12 weeks postoperatively using a previously described method based on ultrasound and anthropometric measurements [18]. This method estimates muscle volume from ultrasound measurements of muscle thickness combined with anthropometric measurements of lower-leg length and circumference. A detailed description of the estimation procedure is provided in S5.

##### Heel-rise test

At 12 weeks postoperatively, participants attempted a single-leg heel rise on a flat surface, with the ankle in a neutral position and the knee extended. A repetition was considered successful if the heel rose at least 2 cm. Heel-rise height and the number of repetitions were quantified using the MuscleLab system (Ergotest Innovation AS, Stathelle, Norway).

#### Protocol deviations

Several protocol deviations were documented during the study. NMES1 had inconsistent attendance at physical therapy sessions, with only three sessions documented in the electronic medical record (EMR). However, the participant completed the study and was among the participants who were able to perform the heel-rise test. NMES3 missed the Week 1 orthopedic outpatient visit because of out-of-state travel.

Additionally, four ultrasound (US) assessments were performed outside their predefined assessment windows. Three assessments (two Week 6 and one Week 12) were performed one day before the corresponding assessment window began (NMES2, Control, and NMES5). One Week 12 US assessment was performed one day after the end of the predefined assessment window (NMES6). These scheduling deviations occurred because of participants’ availability constraints. All deviations were documented during the study and are reported for transparency.

#### Statistical analysis

Because this study was designed as a pilot feasibility study, analyses were primarily descriptive. Exploratory clinical outcomes were also summarized using descriptive statistics and are presented as mean ± standard deviation (SD), where appropriate. No inferential statistical analyses or hypothesis testing were performed because the study was not designed or powered to evaluate treatment efficacy or detect statistically significant between-group differences.

## Results

### Phase I: Estimation of tendon load tolerance during healing

Longitudinal SWE measurements from the Phase I cohort (n = 10) demonstrated a progressive increase in the injured-to-contralateral tendon SWE ratio between weeks 2 and 12 after Achilles tendon repair (Fig 5A). The mean SWE ratios were approximately 0.30, 0.42, 0.51, and 0.63 at weeks 2, 4, 6, and 12, respectively. This temporal pattern was broadly consistent with the progressive increase in tendon stiffness reported in previous longitudinal studies by Zellers et al. (2019) [19]. The SWE ratios observed in the present cohort were lower than those reported by Yoshida et al. (2023) [20], although absolute values varied across cohorts (Fig 5B). The lower SWE ratios observed in the present cohort were therefore used as a conservative basis for biomechanical modeling of the recovering tendon and estimation of its load-tolerance boundary.

**Fig 5.**
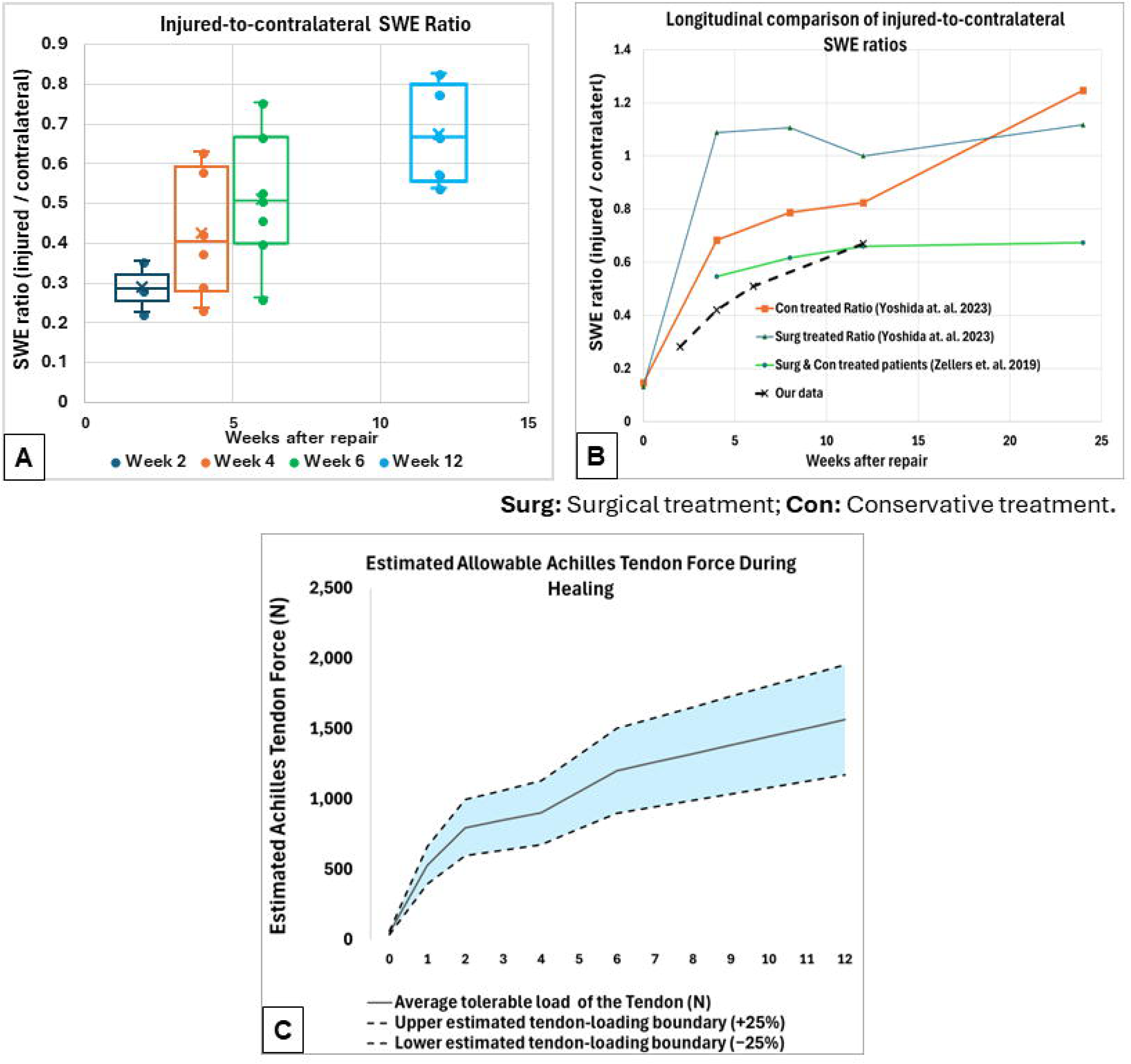
Calculation of the tendon’s tolerable load during NMES treatment. (A) Box plot of SWE measurements for the injured and healthy tendons. (B) Comparison of SWE ratios obtained from our measurement with published literature [24, 25] . (C) Estimated tolerable load of the tendon during healing.

A time-dependent tendon load-tolerance boundary was then derived using the Equations described in S3 Appendix and the observed progression in SWE-derived tendon stiffness (Fig 5C). In parallel, the range of Achilles tendon forces expected during maximally tolerated NMES in healthy individuals was estimated using the calculations described in phase II. These two estimates were compared to establish the biomechanical basis for progression of the NMES protocol.

### Phase II: Quantify NMES-induced load

The objective of Phase II was to quantify the effects of electrode placement, stimulation intensity, and muscle coverage area on the force generated by NMES-induced calf-muscle contractions and the associated loading transmitted to the Achilles tendon. Four electrode placements (I–IV) were evaluated. Stimulation was performed at plantar-flexion angles of 0°, 10°, 20°, and 30°, using a stimulation frequency of 50 Hz and a pulse width of 300 µs.

#### Effect of stimulation intensity and electrode placement

As shown in Fig 6A, the NMES-induced force generally increased with stimulation intensity across the four electrode placements. However, the relationship was nonlinear, with the force response tending to approach a plateau at higher stimulation intensities. The response also varied according to electrode placement. On average, placements I, II, and III, which covered relatively smaller regions of the calf muscle, generated lower forces than placement IV, which stimulated a larger muscle area. Placement IV exhibited a steeper increase in force and approached its plateau at a lower stimulation intensity than the other placements.

**Fig 6.**
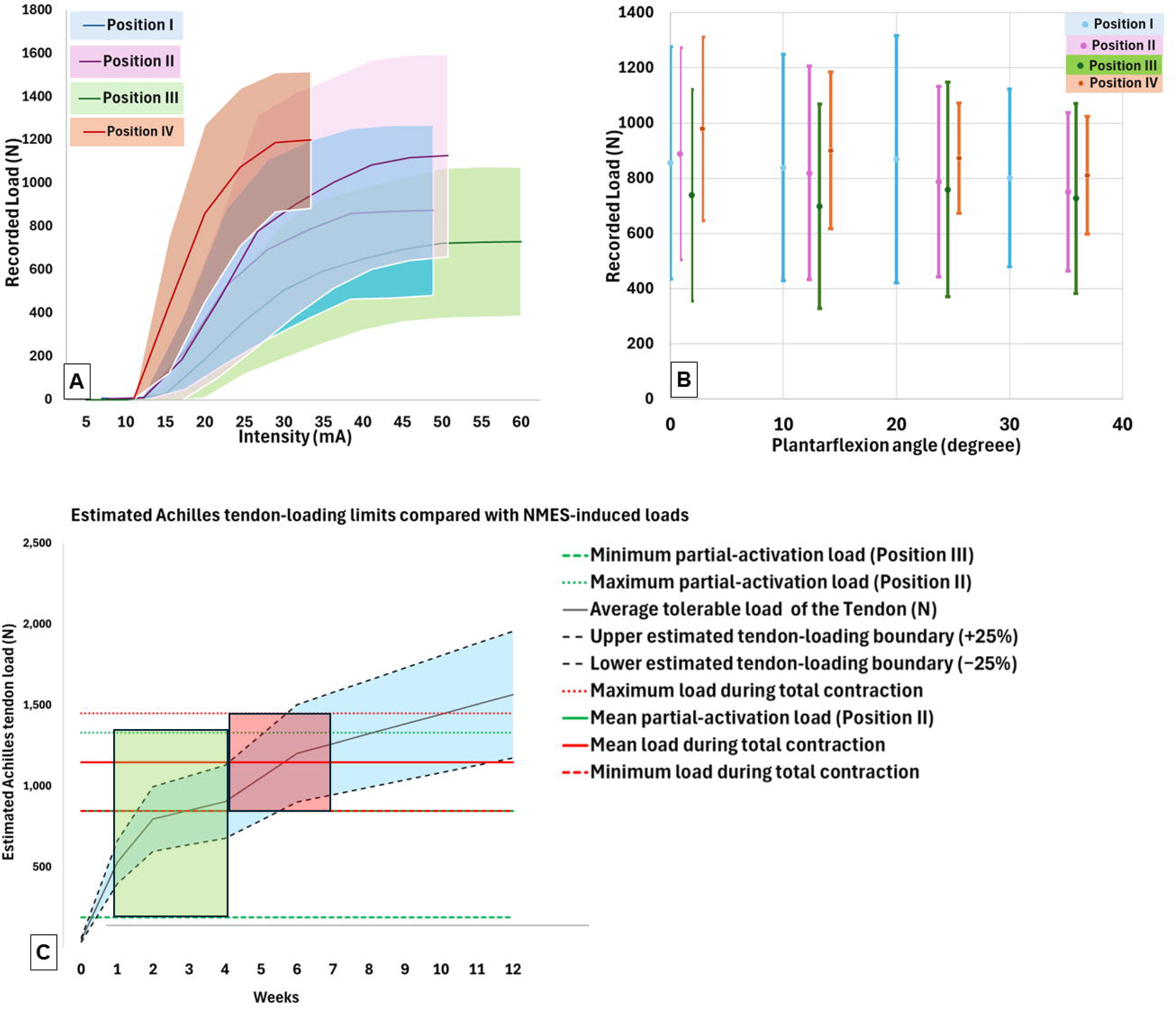
NMES-induced force and estimated Achilles tendon loading during healing. (A) Mean force–intensity relationships for four electrode placements at 0° plantar flexion; shaded bands represent ±1 SD. (B) NMES-induced loads at plantar-flexion angles of 0°, 10°, 20°, and 30°. (C) Estimated NMES-induced loads during partial and total muscle contraction compared with the time-dependent estimated tendon-loading boundary (±25%) during healing. These comparisons inform the proposed progression of NMES-induced muscle activation during rehabilitation. Green rectangle shows the loading boundary from week 1 to week 4 and the red rectangle shows the loading boundary from 4 to week 7.

#### Effect of plantar-flexion angle

Fig 6B compares the recorded loads across the four electrode placements at plantar-flexion angles of 0°, 10°, 20°, and 30°. The differences associated with plantar-flexion angle appeared relatively small compared with the differences observed between electrode placements. Thus, within the range of angles investigated, electrode placement appeared to have a greater influence on the NMES-induced force response than plantar-flexion angle. This observation should be interpreted within the tested range of stimulation and joint positions.

#### Implications for the proposed NMES protocol

The estimated NMES-induced Achilles tendon loads were subsequently compared with the estimated tolerable tendon-loading limits during the healing period (Fig 6C). This comparison suggested that NMES could potentially generate loads exceeding the estimated tolerable loading boundary during the early stage of healing. This could occur even when partial muscle activation was targeted, provided the intensity was high enough.

Based on previous studies, visible contractions without reported pain were obtained at stimulation intensities of approximately 16–26 mA [21]. To characterize the potential loading associated with stronger stimulation, a stimulation intensity of approximately 30 mA was used as the threshold for defining the loading boundaries during both partial and total calf-muscle activation. Fig 6C compares these estimated NMES-induced loads with the estimated time-dependent tendon-loading boundary. For partial muscle activation, the minimum estimated load (mean − SD) was 190 N at electrode placement III, and the maximum estimated load (mean + SD) was 1,331 N at placement II. Placement II produced the highest mean partial-activation load (among all the placements), at 846 N. For total calf-muscle contraction, the average estimated load was 1,148 N, with mean − SD and mean + SD values of 846 N and 1,451 N, respectively.

These comparisons illustrate the range of estimated tendon loading associated with different levels of NMES-induced muscle activation and how these loads relate to the estimated loading boundaries throughout the healing process. The results provide a model-informed rationale for progressively increasing the level of muscle activation during rehabilitation. However, these loading boundaries represent estimates rather than direct measurements of the load tolerated by a healing Achilles tendon. Therefore, throughout the study, we consistently emphasize that patients should not increase stimulation intensity beyond their pain tolerance and should promptly report any pain, discomfort, or difficulties encountered during rehabilitation.

### Development of the NMES protocol

Based on the load-tolerance model, a progressive NMES protocol was designed to limit the estimated tendon loading throughout the healing process. The protocol targeted individual components of the calf muscle (the medial gastrocnemius, lateral gastrocnemius, and soleus) separately to achieve partial contractions during the early phase of NMES treatment. NMES treatment was initiated only after the first postoperative week, when clinically feasible, and the partial-contraction phase—kept within the intensity and pain thresholds—was continued through the first three weeks of NMES treatment. This approach aimed to generate controlled muscle contractions while minimizing the total force transmitted through the healing tendon. From the fourth through the end of sixth week of NMES treatment, the protocol progressed to stimulation of the entire calf muscle group to produce stronger contractions. Electrode placement for each phase and the complete set of stimulation parameters (frequency, pulse width, and duty cycle) is shown in table 1. Participants were instructed not to increase the stimulation intensity beyond their individual tolerance and to avoid stimulation that caused pain at the Achilles tendon repair site.

**Table 1.** NMES protocol plan.

| **Postoperative Period** | **Pad placement (see Figure 3)** | **Session duration × Sessions/day** | **Intensity** | **Purpose** |
|---|---|---|---|---|
| **Day 0-6 after surgery** | – | – | NMES withheld | Recruitment time |
| **Week 1 of NMES treatment** | I, II, III | 10 × 1 | Max comfortable intensity | Introduce NMES with limited electrode configuration |
| **Weeks 2-3 of NMES treatment** | I, II, III | 10 × 2 | Max Comfortable intensity | Partial contractions of individual muscles |
| **Weeks 4-6 of NMES treatment** | IV | 20 × 2 | Max Comfortable intensity | Stimulated the entire calf muscle group to generate |
| **Frequency (Hz)** | **Pulse width (µs)** | **Duty cycle (on: off)** | *PW = Pulse width (µs); DC = Duty Cycle in seconds; Freq = Frequency (Hz) |  |
| **50** | 300 | 5 s ON / 5 s OFF |  |  |

**Table 2.** Characteristics of participants enrolled in Phase III.

| **Age group** | **Sex** | **Code** | **BMI** | **Surgeon** | **Type of Surgery** | **Mechanism of Injury** | **Study completion status** |
|---|---|---|---|---|---|---|---|
| 20-30 | M | NMES1 | 23.8 | Dr. 1 | Open | Recreational activity | Completed |
| 30-40 | M | NMES2 | 30.4 | Dr. 1 | Open | Recreational activity | Completed |
| 50-60 | F | Control | 20.1 | Dr. 2 | Open | Recreational activity | Completed |
| 30-40 | M | NMES3 | 23.6 | Dr. 3 | MIS | Recreational activity | Completed |
| 30-40 | M | NMES4 | 23.4 | Dr. 2 | Open | Recreational activity | Completed |
| 30-40 | M | NMES5 | 25.3 | Dr. 2 | Open | Recreational activity | Completed |
| 50-60 | M | NMES6 | 30 | Dr. UD1 | Open | NA | Completed |
| 30-40 | M | NMES7 | 25.7 | Dr. 3 | MIS | Recreational activity | Completed |

Open = open surgery; MIS = minimally invasive surgery; M = male; F = female.

### Phase III: Pilot feasibility evaluation

Participant characteristics are summarized in Table 2.

#### Feasibility Outcomes

##### Safety

No adverse events were observed during the six-week intervention period. Specifically, there were no reports of tendon re-rupture, severe pain, or clinically significant skin irritation associated with NMES. These findings provide preliminary evidence supporting the feasibility of implementing the protocol without observed adverse events in this small cohort.

##### Adherence

All six participants in the NMES group completed the six-week intervention. Based on device logs and participant self-reports, adherence was categorized as excellent (n = 2), good (n = 1), or fair (n = 3), with an overall adherence rate exceeding 85%. These findings indicate that participants were generally able to follow the prescribed NMES protocol over the intervention period.

##### Acceptability

The protocol was acceptable to participants and could be implemented independently at home following a single training session. All seven participants in the NMES group were able to operate the NMES device independently. Two minor technical issues related to NMES device usage occurred during the intervention and were successfully resolved. These events highlight the need for further simplification and improvement of the device interface to minimize the potential for setup errors. Participant interest in continuing NMES beyond the prescribed six-week intervention period also provided a qualitative indication of favorable acceptance of the intervention.

### Exploratory outcomes

#### Daily activity monitoring

Daily pain level, step count, and the percentage of body weight applied to the injured limb were collected remotely through electronic surveys administered by email for up to six weeks (42 days). The successful collection of these repeated daily measures demonstrates the feasibility of remote monitoring during early Achilles tendon rehabilitation. Daily measurements were aggregated to calculate weekly averages for each participant.

Fig 7A illustrates the changes in weekly pain levels across the seven participants. Fig 7B presents the percentage of body weight applied to the injured limb, where 0% represents no weight-bearing and 100% represents walking without crutches/cane. Fig 7C presents the mean weekly step count. Step counts were not differentiated according to the mode of ambulation (e.g., use of crutches versus a scooter).

**Fig 7.**
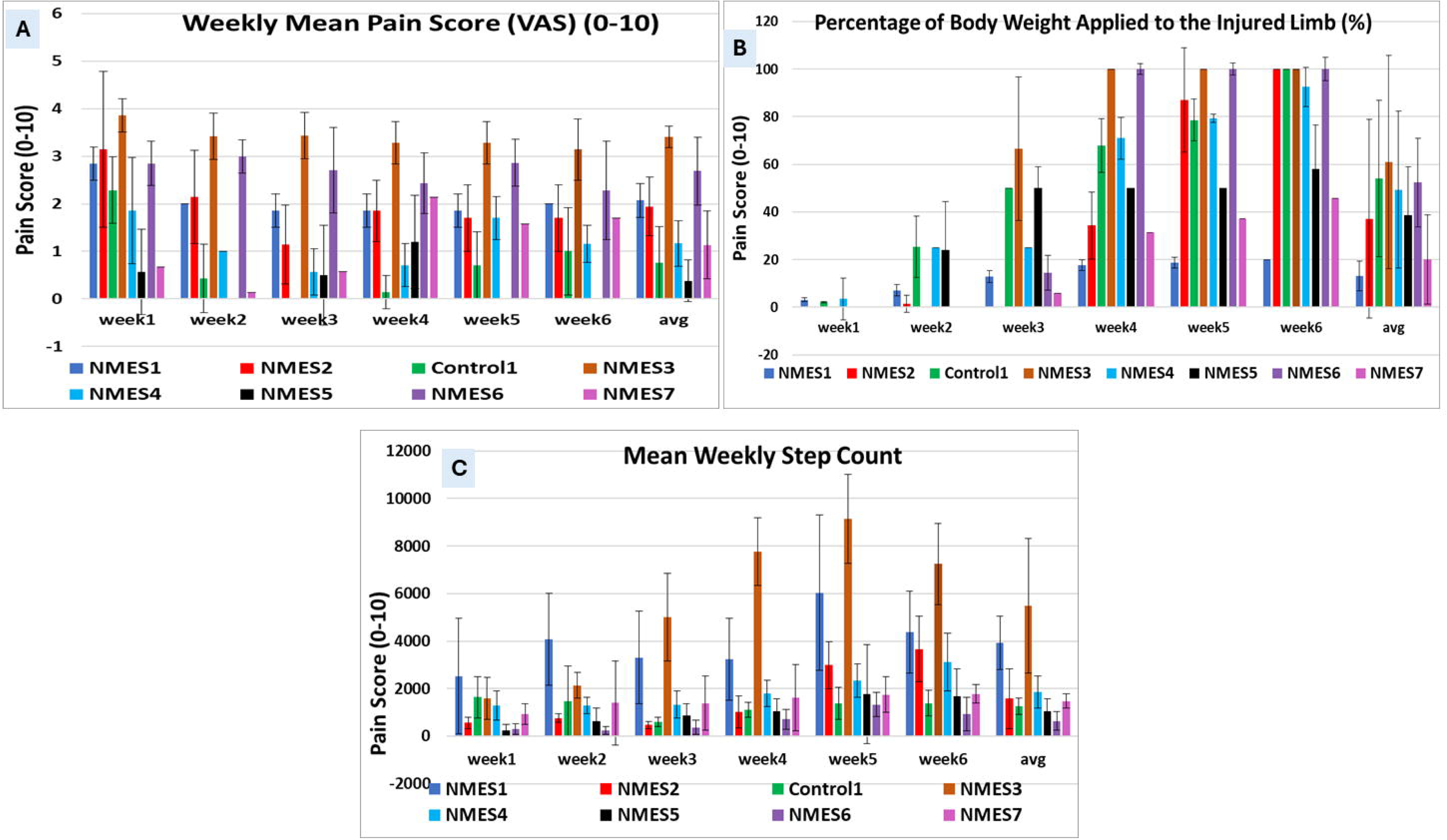
Daily evaluation metrics: A) Weekly mean pain scores (VAS) for each participant. B) Weekly mean percentage of body weight applied to the injured limb where 0% represents no weight-bearing, whereas 100% represents full, unassisted weight-bearing. C) Weekly mean daily step count for each participant. Step counts were not differentiated according to the mode of ambulation (e.g., use of crutches or scooter). Error bars represent standard deviation.

#### PROMs at 6 and 12 Weeks

Formal patient-reported outcome measures were administered at 6- and 12-week post-operation via email. Fig 8 presents the individual participant results for ATRS, FAOS, PAS, and the Tampa Scale.

**Fig 8.**
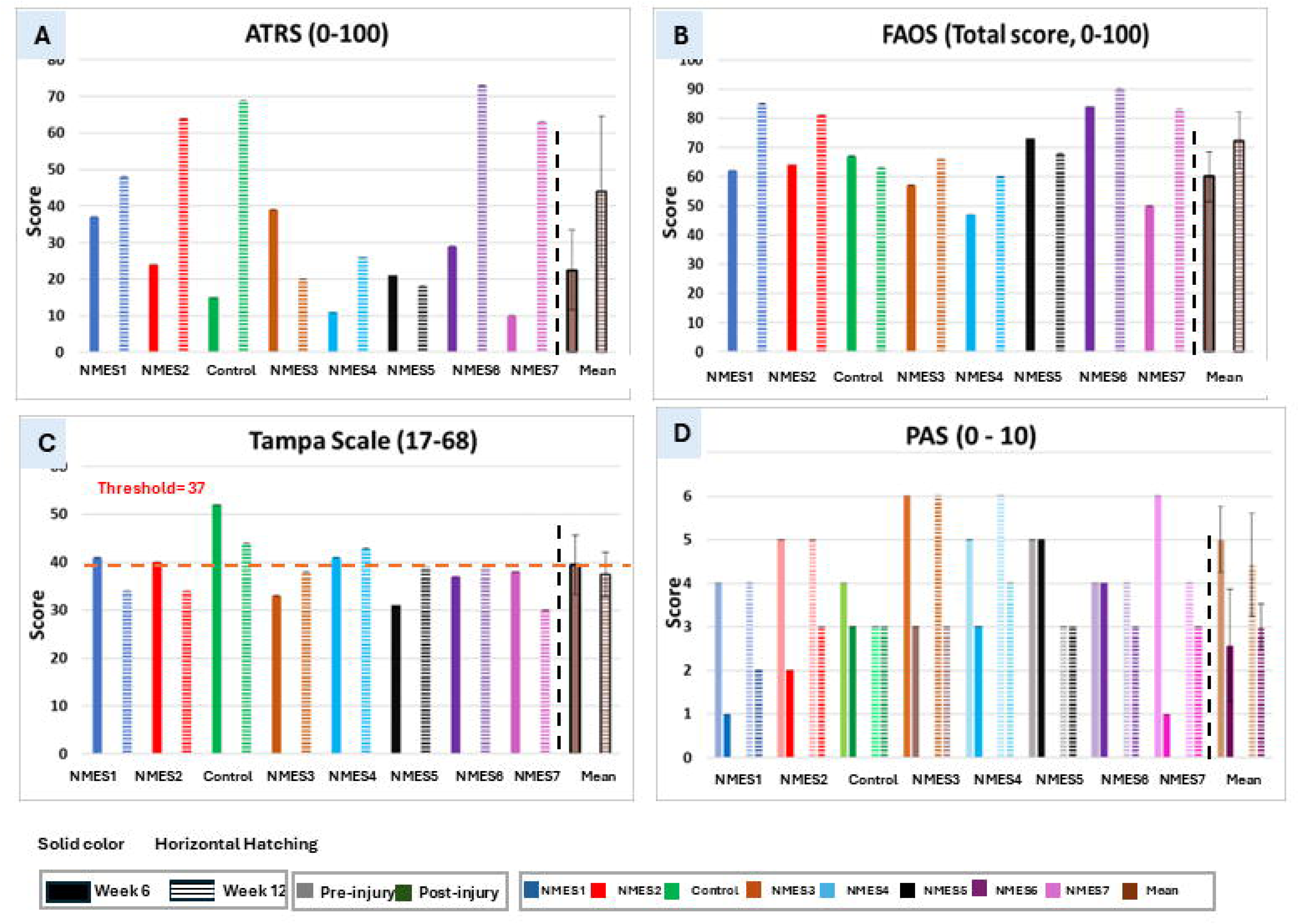
PROMs at 6 and 12 weeks: A) ATRS, B) FAOS, C) Tampa Scale for Kinesiophobia, D) PAS.

The ATRS (Fig 8A) is scored from 0 to 100, with higher scores indicating better perceived recovery. The FAOS (Fig 8B) assesses five domains: Pain, Symptoms, Activities of Daily Living, Sports/Recreational Activities, and Quality of Life. Each domain is scored from 0 (extreme problems) to 100 (no problems). For descriptive purposes, the total FAOS score is presented in Fig 8 rather than the individual domain scores.

The Tampa Scale (Fig 8C) is a 17-item questionnaire assessing fear of movement or re-injury (kinesiophobia), with total scores ranging from 17 to 68. Scores ≥ 37 indicate significant fear of movement/re-injury. Because Tampa Scale assesses fear-related attitudes rather than functional recovery directly, changes in scores between 6 and 12 weeks were interpreted descriptively.

The PAS (Fig 8D) includes a single question assessing perceived physical activity level, with pre-injury activity level and postoperative values at 6 and 12 weeks presented descriptively. PROMs were self-reported and did not specifically account for the use of assistive devices, such as crutches or scooters, which may have influenced perceived activity level and mobility during the early recovery period.

#### Results for clinical evaluation

Ultrasound-based estimates of gastrocnemius and soleus muscle volumes at 6 and 12 weeks postoperatively are presented in Fig 9A and Fig 9B, respectively, expressed as ratios of the volume of the injured limb to that of the contralateral limb. A ratio of 1.0 represents equal estimated muscle volume between the injured and contralateral limbs. Fig 9C presents heel-rise performance at 12 weeks postoperatively. Only two participants (NMES1 and NMES2) were able to complete the heel-rise test at the 12-week assessment. These results are presented descriptively. A summary of individual participant outcomes at weeks 6 and 12 is provided in Table 3.

**Fig 9.**
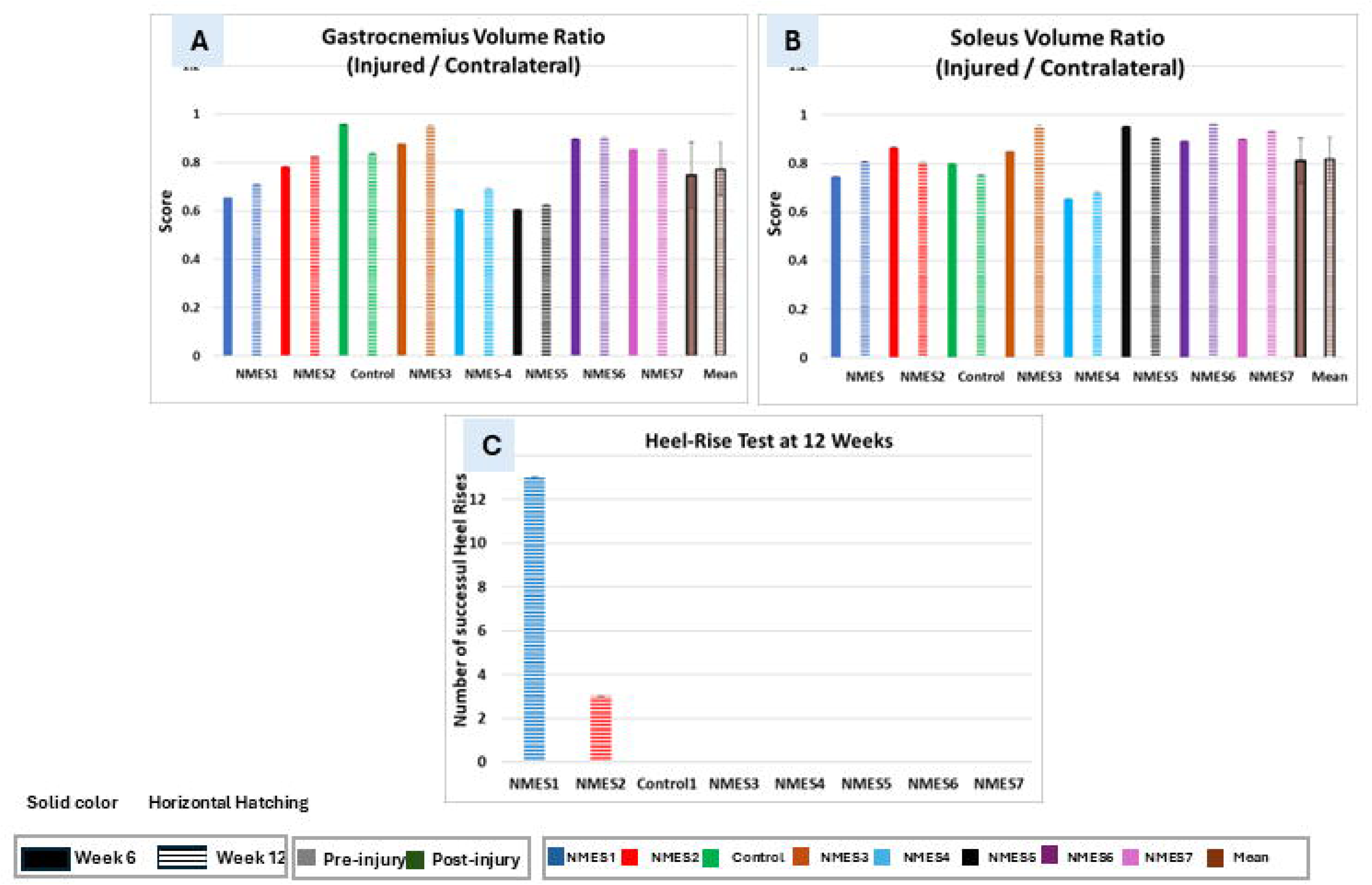
Exploratory clinical outcomes at 6 and 12 weeks postoperatively. (a) Gastrocnemius muscle-volume ratio, expressed as the estimated volume of the injured limb relative to the contralateral limb. (b) Soleus muscle-volume ratio expressed using the same method. A ratio of 1.0 indicates equal estimated muscle volume between the injured and contralateral limbs. (c) Number of successful heel rises completed at the 12-week assessment; only participants who were able to complete the heel-rise test are shown

**Table 3.** Summary of participant outcomes at week 6 and week 12.

| **ID** | **Surgeon** | **VAS (avg)** | **Walking Steps (avg / Wk1)** | **Load Bearing (%) (avg / Wk1)** | **Mobility Device Used** | **NMES Use** | **Immobilization Type** | **ATRS Wk12 (Δ vs. Wk6)** | **FAOS Wk12 (Δ vs. (Wk6)** | **Δ Physical Activity Wk6 / (Wk12)** | **Tampa Scale (Wk6 / Wk12)** | **Muscle Volume Wk12 (Gas, Sol, %)** | **Heel-Rise Reps (Injured Leg)** |
|---|---|---|---|---|---|---|---|---|---|---|---|---|---|
| **NME1** | Dr. 1 | 2.1 | 3927 / 2519 | 13 / 3 | Crutches | Fair | Boot | 48 (↑11) | 85 (↑23) | ↓3 / (↓2) | 41 / 34 | 70 / 80 | 13 |
| **NME2** | Dr. 1 | 1.94 | 1573 / 554 | 37 / 0 | Crutches | Good | Boot | 64 (↑40) | 81 (↑17) | ↓3 / (↓2) | 40 / 34 | 82 / 80 | 3 |
| **Control1** | Dr. 2 | 0.76 | 1263 / 1634 | 54 / 2 | Crutches + Scooter | N/A | Cast 3 wks → Boot | 69 (↑54) | 63 (↓4) | ↓1 / (0) | 52 / 44 | 83 / 76 | 0 |
| **NMES3** | Dr. 3 | 3.4 | 5481 / 1592 | 61 / 0 | Scooter | Excellent | Short 1wk → Boot | 20 (↓19) | 66 (↑9) | ↓3 / (↓3) | 33 / 38 | 95 / 96 | 0 |
| **NMES4** | Dr. 2 | 1.1 | 1864 / 1300 | 49 / 3.5 | Scooter | Fair | Cast 3 wks → Boot | 26 (↑15) | 60 (↑13) | ↓2 / (↓2) | 41 / 43 | 69 / 68 | 0 |
| **NMES5** | Dr. 2 | 0.4 | 1045 / 252 | 39 / 0 | Crutches | Fair | Cast 3 wks → Boot | 18 (↓3) | 68 (↓5) | 0 / (0) | 31 / 39 | 62 / 90 | 0 |
| **NMES6** | Dr. UD1 | 2.8 | 643 / 301 | 52 / 0 | Crutches | NA | NA | 73 (↑44) | 90 (↑6) | ↓0 / (↓1) | 37 / 39 | 85 / 96 | 0 |
| **NMES7** | Dr. 3 | 1.1 | 1456 / 918 | 19 / 0 | Crutches | Excellent | Cast 3 wks → Boot | 63 (↑53) | 83 (↑33) | ↓5 / (↓1) | 38 / 30 | 85 / 93 | 0 |

Table Notes:
**VAS:** Visual Analog Scale for pain (0–10), averaged over the first 42 days post-operation; higher values indicate greater pain.
**Walking Steps:** Average number of daily steps over 42 days and in Week 1 post-operation.
**Load Bearing (%):** Patient-reported estimate of weight-bearing ability as a percentage of full body weight, averaged over 42 days and Week 1. A value of 0% indicates no load, while 100% represents the maximum load the tendon experiences during regular walking.
**Mobility devices used:** Mobility aid used during recovery (e.g., crutches or scooters).
**NMES Adherence:** Subjective patient-reported adherence and contraction intensity for the NMES group, or “Control”
• **Excellent:** Highest tolerable intensity; device used consistently (missed fewer than 3 days).
• **Good:** Device missed fewer than 3 days, moderate contraction.
• **Fair:** Device was forgotten for ~5 days; moderate contractions.
Note: Contraction strength was based on patient description, not quantitative measurement. Patient adherence was verified during visits by checking the device memory.
**ATRS:** Achilles Tendon Total Rupture Score (0–100); higher scores indicate better function. Δ = change from Week 6 to Week 12.
**FAOS:** Foot and Ankle Outcome Score (0–100); higher scores indicate better outcomes. Δ = change from Week 6 to Week 12.
**Physical Activity Scale:** Change in a patient’s self-reported activity level before and after injury reported for both week 6 and week 12 (after-before)
**Δ:** Changes, **Wk:** Week, **avg:** average
**Tampa Scale:** Measures fear of re-injury (17–68); lower scores indicate less fear.
**Muscle Volume (Ultrasound-Based Estimation):** Percent muscle recovery at Week 12 compared to the contralateral (uninjured) side.
**Heel-Rise Test:** Test conducted in Week 12; number of single-leg heel-rise on the injured leg.

## Discussion

This pilot feasibility study developed and preliminarily implemented a tendon load-guided neuromuscular electrical stimulation (NMES) protocol for rehabilitation following Achilles tendon repair (ATR). The approach integrated three components: (1) estimating changes in tendon load tolerance during healing using shear-wave elastography (SWE) measurements and published biomechanical relationships; (2) quantifying NMES-induced force under different electrode placements and stimulation configurations; and (3) evaluating the feasibility of implementing the resulting progressive protocol in a small home-based cohort. The principal contribution of this study is the development and preliminary implementation of a biomechanically informed framework for NMES progression, rather than evidence of clinical efficacy.

A major challenge in early ATR rehabilitation is balancing the potential benefits of muscle activation with the limited mechanical capacity of the healing tendon. Because tendon tensile capacity cannot be measured directly in vivo during healing, we combined SWE-derived stiffness ratios with published relationships between tendon elastic modulus and ultimate tensile stress to estimate a time-dependent tendon load-tolerance corridor. The Phase I cohort demonstrated a progressive increase in the injured-to-contralateral tendon stiffness ratio from weeks 2 to 12, broadly consistent with previously reported longitudinal observations [19]. These findings provided a basis for estimating changes in tendon mechanical capacity and informing the proposed timing of NMES progression. However, the resulting load-tolerance corridor represents a model-based estimate rather than a directly measured or clinically validated safety threshold.

Phase II characterized the mechanical forces associated with different NMES configurations. The findings indicated that NMES-induced force varied with electrode placement and stimulation intensity, with a nonlinear relationship between intensity and force. This phase helped define an NMES protocol designed to better align with the loading requirements of the healing tendon.

Willingness to participate was high: eight of nine eligible patients agreed to participate, and all enrolled participants completed the study. No adverse events, including re-rupture, severe pain, or clinically significant skin irritation, were observed during the six-week intervention period. Participants were also able to use the NMES device independently at home following training, and overall adherence exceeded 85%. Together, these findings support the feasibility of implementing the protocol in a home-based setting, although the small sample size does not permit definitive conclusions regarding safety. The minor technical difficulties experienced by one participant, which resulted from an unintended change in the NMES device settings, also highlight the need for simplified, patient-proof interfaces and improved device safeguards.

As summarized in Table 3, exploratory observations suggested that participants with higher adherence and step counts, such as NMES3, NMES6, NMES7 tended to show greater preservation of muscle volume. However, the small sample size and particularly the single control participant preclude definitive conclusions regarding the effect of NMES on muscle preservation. Moreover, preservation of muscle volume did not necessarily correspond to better functional performance. For example, participant NMES3 achieved excellent adherence and preserved muscle mass but was unable to perform the single-leg heel-rise at 12 weeks due to pain, which reached 5–6 out of 10 during testing. The test was stopped to avoid excessive loading during the assessment. In contrast, NMES1 and NMES2 were the only participants able to complete the heel-rise test at 12 weeks. These results echo prior findings, such as those from Hyer et al. (2021) [22] which reported that although NMES may slow muscle atrophy, PROMs surveys did not show any statistically significant differences between the sham and treatment groups.

The variability in heel-rise performance shows that other factors can play a role in ATR rehabilitation. Potential contributing factors include variations in surgical technique [23], early mobility and accelerated rehabilitation strategies [24], the timing of weight-bearing progression [25], and the type of immobilization. Additional factors may include changes in muscle architecture (e.g., muscle volume [26], fascicle length [27]), alterations in Achilles tendon characteristics (e.g., increases in length [28] and cross-sectional area [29]), changes in material properties [13, 30], and potential neural injury during the initial trauma or surgery [31, 32].

Another important observation was the limited correspondence between patient-reported outcome measures and objective clinical measures. ATRS, FAOS, PAS, and the Tampa Scale did not consistently align with measures such as heel-rise performance or muscle-volume retention. This finding suggests that PROMs may provide complementary information but may not adequately capture all aspects of functional recovery following ATR, particularly during the early postoperative period. Future ATR rehabilitation trials may therefore benefit from combining PROMs with objective measures of muscle morphology and functional performance.

Several limitations should be considered when interpreting these findings. First, the study was initially registered with a planned enrollment of 50 participants; however, actual recruitment was substantially lower than anticipated (n = 8), primarily due to the lower-than-expected number of surgical procedures performed at the participating clinics. Because this was a pilot feasibility study, the small sample was retained to evaluate feasibility, but this limitation precludes definitive statistical conclusions regarding efficacy. Second, the inclusion of only one control participant substantially limits generalizability. Third, variations in surgical technique and surgeon-specific rehabilitation protocols, including immobilization type and weight-bearing progression, were not controlled and may have influenced the observed outcomes. Fourth, NMES intensity and contraction strength were not directly measured and instead relied partly on patient-reported information, introducing potential uncertainty in the actual stimulation dose delivered. Finally, although the tendon load-tolerance model was based on SWE measurements, published biomechanical relationships, and conservative parameter selection, it remains a theoretical estimation framework that has not been validated against direct in vivo tendon-force measurements or finite element analysis. Consequently, the modeled load-tolerance corridor should be interpreted as an estimate for guiding NMES progression rather than a direct measurement of the mechanical safety limit of the healing tendon.

## Conclusion and Future Direction

This pilot feasibility study demonstrated that a tendon-load-guided NMES protocol was feasible for early rehabilitation after ATR, with no adverse events observed in this small cohort. By integrating shear wave elastography and biomechanical modeling, we established a method to tailor stimulation parameters according to the tendon’s estimated healing capacity. This approach enabled early activation of the calf muscles while remaining within the modeled tendon mechanical tolerance. Participants successfully implemented the protocol at home.

Future research should focus on conducting larger, adequately powered randomized controlled trials to establish efficacy and generalizability. Future trials must standardize surgical procedures and rehabilitation protocols to reduce the potential influence of confounding factors. Next-generation NMES devices with built-in compliance and intensity monitoring could provide more accurate dosing and improve data quality. Finally, incorporating telehealth-enabled designs may allow broader recruitment, remote monitoring, and scalable clinical translation.

## Supporting Information

**S1 Table. Summary of Previous NMES Studies.**

**S2 CONSORT Checklist.**

**S3 Appendix. Estimation of tendon load tolerance during healing.**

**S4 QR code for the instructional video.**

**S5 Appendix. Ultrasound-Based Estimation of Gastrocnemius and Soleus Muscle Volume.**

**S6 Study Protocol and Consent form**

## Data Availability

all the necessity data was located in the supplementary materials.

## Acknowledgements

The authors also sincerely thank Mr. Brian Sonak from the Survey Research Center (SRC) at Penn State University for his invaluable assistance in developing and managing the REDCap environment. Furthermore, the authors are deeply grateful to Dr. Karin Grävare Silbernagel and her group at the University of Delaware for their expert guidance in refining the study protocol and for recruiting one patient and collecting the ultrasound (US) data. Special thanks are extended to Dr. Paul Sherbondy (Penn State Medicine) for his assistance in patient recruitment and for providing valuable feedback. Finally, the authors thank all participants for their motivation, kindness, and time devoted to this study, and for their repeated encouragement and hope that this research advances science.

## Authors’ contributions

**Shabnam Rahimnezhad Baghche Jooghi:** Data curation, Formal analysis, Investigation, Project administration, Writing – original draft, review & editing.

**Heer Patel:** Investigation, Data curation, Writing – review & editing.

**Sarah Thompson Murray:** Investigation, Methodology

**Morgan Voulo:** Investigation

**Dov Bader:** Conceptualization, Resources, Writing – review & editing.

**Cristy N. French:** Investigation, Writing – review & editing.

**Paul Herickhoff:** Resources, Writing – review & editing.

**Daniel Humberto Cortes Correales:** Conceptualization, Funding acquisition, Methodology, Project administration, Supervision, Writing – review & editing.

## List of abbreviations

ACL: Anterior Cruciate Ligament
ATR: Achilles Tendon Rupture
ATRS: Achilles Tendon Total Rupture Score
CSA: Cross-Sectional Area
FAOS: Foot and Ankle Outcome Score
IRB: Institutional Review Board
NMES: Neuromuscular Electrical Stimulation
PAS: Physical Activity Scale
PROMs: Patient-Reported Outcome Measures
RCT: Randomized Controlled Trial
REDCap: Research Electronic Data Capture
ROI: Region of Interest
SWE: Shear Wave Elastography
Tampa Scale: Tampa Scale for Kinesiophobia
CONSORT: Consolidated Standards of Reporting Trials

---

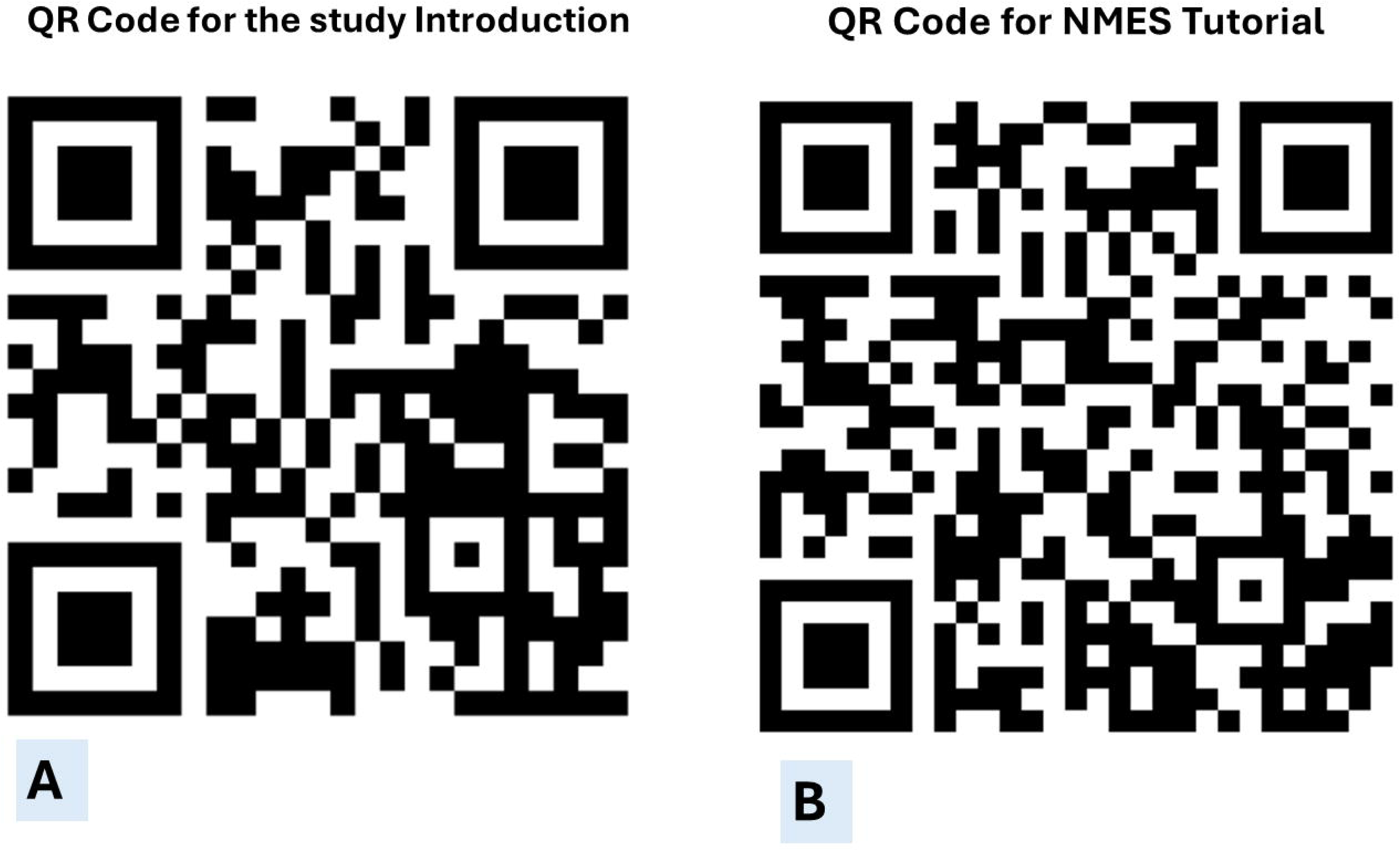

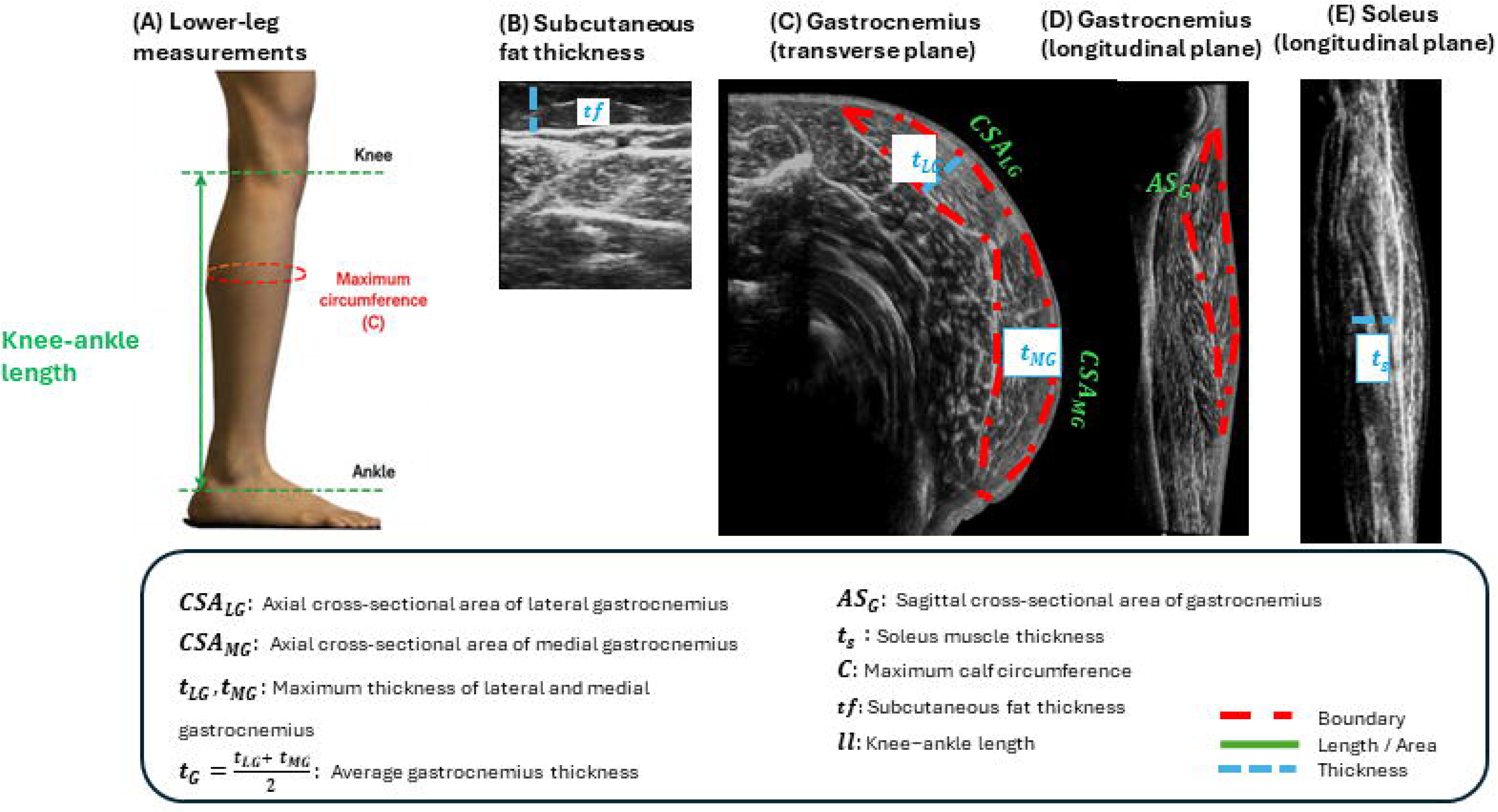

